# Physical activity and sedentary behavior among brazilian students before and after COVID-19 pandemic

**DOI:** 10.64898/2026.12.29.26371688

**Authors:** Vitor Gabriel Soares Araújo, Fernanda Gomes Camilo

## Abstract

**Introduction:** The COVID-19 pandemic changed adolescents’ lifestyles, potentially affecting physical activity and sedentary behavior. However, nationally representative analyses comparing these indicators before and after the pandemic remain scarce.

**Aim:** To analyze changes in physical activity and sedentary behavior among Brazilian school students before and after the COVID-19 pandemic.

**Methods:** Cross-sectional study including 216,587 students aged 13–17 years who participated in the 2019 and 2024 editions of the National Survey of School Health (PeNSE). Weekly physical activity, classified as sufficient (≥300 minutes/week), daily television viewing time, and daily sitting were assessed. Descriptive analyses and Poisson regression with robust variance were performed.

**Results:** The proportion of students watching television for >3 hours/day increased from 25.1% to 46.3%, whereas the proportion reporting >3 hours/day of sitting time decreased from 54.5% to 50.7%. The prevalence of sufficient physical activity increased from 28.6% to 31.6%, and the weekly mean increased from 224.0 to 234.1 minutes. In the adjusted model, female sex (PR=0.52; 95%CI: 0.50-0.54) and sitting time exceeding 3 hours/day (PR=0.93; 95%CI: 0.90-0.96) were associated with a lower prevalence of sufficient physical activity. Students attending private schools had a higher prevalence (PR=1.11; 95%CI: 1.07-1.15).

**Conclusion:** Despite the increase in sufficient physical activity, most students remained below this level. Increased television viewing time and differences associated with sex and school administrative status reinforce the need for strategies to promote physical activity and reduce sedentary behavior.

## INTRODUCTION

Adolescence is a critical window of development, marked by biological and psychosocial transformations that shape lifestyle habits with lasting effects on the health profile throughout life^1,2^, representing a key period for pediatric practice^1^. Among these behaviors, regular physical activity is a modifiable determinant of health that plays a central role in the prevention of noncommunicable chronic diseases, with recognized impacts on cardiovascular^3,4^, metabolic and mental health outcomes in adulthood^4–6^. In this context, the World Health Organization (WHO) recommends that adolescents engage in an average of 60 minutes per day of moderate-to-vigorous intensity physical activity across the week, predominantly aerobic, including activities aimed at strengthening muscle and bone on three days per week^7,8^.

Despite the well-established benefits, the global and Brazilian epidemiological scenario before 2020 indicated a high prevalence of physical inactivity among adolescents^9–11^. The literature indicates that this scenario was aggravated by the COVID-19 pandemic, whose health mitigation measures, including school closures, suspension of physical education classes and restriction of leisure spaces, reduced opportunities for physical activity^12,13^. At the same time, an intensification in the use of digital devices for entertainment and sociability was observed, contributing to the increase in sedentary time^14^.

Although local or regional Brazilian studies with restricted sampling have assessed the active behavior of young people after the period of restrictions, investigations with national representativeness capable of contrasting the epidemiological profile immediately before the pandemic with the consolidated scenario after the return to in-person activities are still scarce^15,16^. In this context, the available findings are heterogeneous, both in Brazil and internationally, ranging from partial recovery of pre-pandemic levels to the persistence of reduced patterns of physical activity in different population subgroups^16,17^.

Given this context, the present study is justified by the need to describe the scenario of physical activity and sedentary behavior among adolescents after the pandemic, compared with the immediately preceding period, guiding public health policies and epidemiological surveillance for this population. The general objective of this work is to analyze changes in the level of accumulated physical activity and in indicators of sedentary behavior between the pre-pandemic (2019) and post-pandemic (2024) periods among Brazilian school students aged 13 to 17 years. Specifically, we sought to describe variations in the prevalences and means of weekly minutes of physical activity and to investigate sociodemographic, school-related and behavioral factors associated with sufficient physical activity (≥300 minutes per week).

## METHODS

This is a retrospective cross-sectional study based on the secondary analysis of microdata from the National Survey of School Health (PeNSE), reported in accordance with the recommendations of the Strengthening the Reporting of Observational Studies in Epidemiology (STROBE) initiative^18^. Developed by the Brazilian Institute of Geography and Statistics (IBGE), PeNSE is part of the national epidemiological surveillance system for the adolescent population, under the support of the Ministry of Health^19^. The present study was intentionally restricted to data from the 2019 and 2024 editions. Data collection for the 2019 edition reflects the baseline profile prior to the global COVID-19 crisis, whereas the 2024 survey mapped the context following the pandemic and the full return to in-person school activities^20,21^.

### Design and Sampling

PeNSE covers students from the 7th year of lower secondary education to the 3rd year of high school in public and private schools throughout Brazil^19–21^. The 2019 and 2024 editions are comparable and use stratified, two-stage (schools and classes) probabilistic cluster sampling, with all students from the selected classes who were present on the day of data collection being invited^20,21^.

The survey sample size was defined based on the estimation of population proportions in each of the geographic strata and seeking to minimize the variability of the estimators. Data collection was carried out using a structured, self-administered questionnaire, applied electronically on mobile devices under the supervision of a team trained by IBGE. The instrument is organized into thematic blocks and allows nonresponse to individual items or to the entire questionnaire^20,21^. Additional details on the questionnaire, the questions used, possible responses to the items, survey reports, microdata and technical notes can be found on the survey’s own website (https://www.ibge.gov.br/estatisticas/sociais/populacao/9134-pesquisa-nacional-de-saude-do-escolar.html?=&t=o-que-e).

Of the 319,708 questionnaires retrieved, those from students aged 13-17 years were included and those with missing data for the variables of interest were excluded, resulting in 216,587 students (Figure 1).

**Figure 1.**
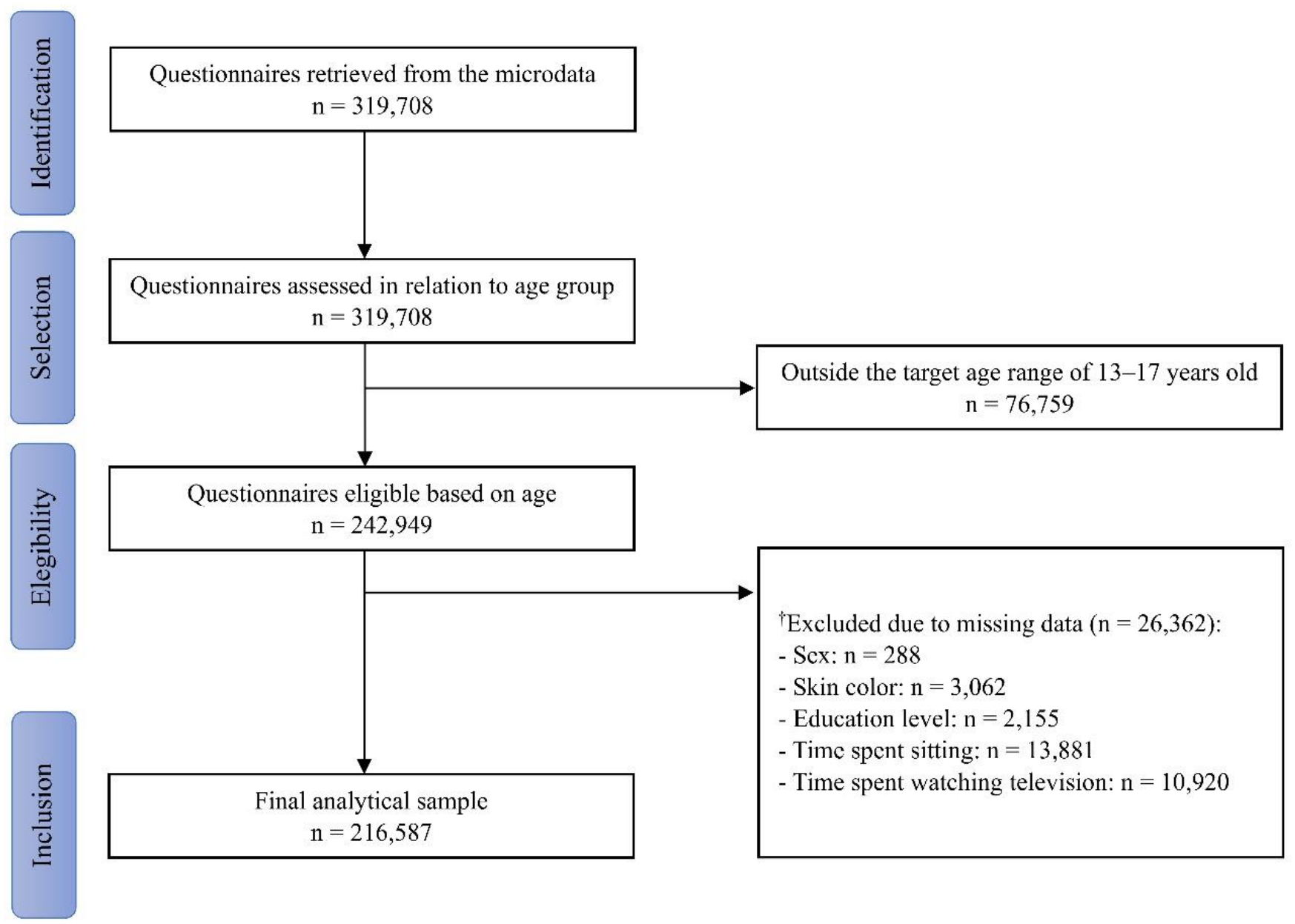
Flowchart of study sample selection. ^†^Categories are not mutually exclusive; participants may have missing data for more than one variable.

### Study Variables

The dependent variable of this study is a continuous synthetic indicator, generated and validated by IBGE itself, which quantifies the total time of accumulated physical activity, in minutes, by students in the seven days prior to the interview^20,21^. It is obtained from the sum of the volume of physical activity computed in three self-reported domains: (1) active commuting to and from school on foot or by bicycle; (2) physical activities or sports during regular physical education classes; and (3) extracurricular physical or leisure activities^20,21^. Subsequently, this score was stratified into levels of physical activity: “Inactive” (0 minutes); “Insufficiently active” (1-299 minutes); and “Sufficient” (≥300 minutes), based on the cut-off points adopted by IBGE^20,21^.

The independent variables are sociodemographic: sex (male and female), age (13-15 years and 16-17 years), region (Northeast, North, South, Southeast and Central-West), skin color (White, Brown, Black, Yellow and Indigenous) and goods and services scale; school-related: school administrative status (public and private) and stage of basic education (lower secondary education and high school); and sedentary behavior (time spent watching television and time spent sitting in front of electronic devices)^20,21^.

Television time and sitting time were assessed using two PeNSE questions based on the seven days prior to the interview. Television time was measured by the question: “How many hours a day do you watch movies, series, soap operas and other programs from digital video platforms on television (TV)? (Do NOT count Saturdays, Sundays and holidays)”. Sitting time was assessed by the question: “How many hours a day do you usually spend sitting, watching television, playing video games, using a computer, cell phone, tablet or doing other activities while sitting? (Do NOT count Saturdays, Sundays, holidays or time spent sitting at school)”^20,21^. The original variables presented ordinal categories of time in hours/day and were recoded into a dichotomous format (“≤3 hours/day” and “>3 hours/day”, adopting as a reference the recommendation of the Brazilian Society of Pediatrics to limit daily screen exposure to a maximum of 3 hours/day among adolescents^22^.

The goods and services scale was calculated by summing the scores assigned to ownership of a cell phone, computer, car, motorcycle, internet access, number of bathrooms in the household and employment of a domestic worker for ≥3 days per week, and was subsequently categorized into tertiles. The score assigned to each item was inversely proportional to its prevalence in the sample.

### Statistical Analysis

Statistical analyses were conducted using *R software* (version 4.5.2; *survey* package), adopting a significance level of 5% and 95% confidence intervals (95%CI). The structure of the complex sampling design and the post-stratification weights were taken into account, according to IBGE technical notes for the interpretation of PeNSE data^20,21^. Absolute frequencies were presented in their raw sample form, whereas relative frequencies and their respective CIs were calculated considering the population weighting of the sampling design. Differences between proportions were assessed using Pearson’s chi-square test with Rao–Scott correction. To compare means between groups, linear regression models were used, employing the robust Wald test.

A descriptive analysis of sociodemographic and school-related characteristics, components of sedentary behavior and level of physical activity was performed, distributed according to the survey reference year. Next, the prevalence of sufficient physical activity (≥300 minutes/week) was computed, overall and by sex, according to survey year. In addition, total accumulated physical activity time was evaluated in its continuous form, estimating means, standard deviations (SD) and percentiles (P10, P25, P50, P75 and P90) by sex, according to survey year.

To assess associations, crude and adjusted prevalence ratios were obtained using Poisson regression models with robust variance, an appropriate method for cross-sectional studies with high-prevalence outcomes. Sufficient weekly physical activity time (≥300 minutes/week) was considered the dependent variable, and geographic region, sex, age group, skin color, school administrative status, stage of basic education, television time, sitting time, tertiles of the goods and services scale and survey year were considered independent variables.

### Ethical Aspects

The National Research Ethics Committee approved the PeNSE 2019 (opinion no. 3.249.268 of 04/08/2019) and PeNSE 2024 (opinion 6.741.092 of 03/04/2024) editions^20,21^. Informed consent was provided by the participants, and the research was approved by the participating institutions and education departments. Because it uses public and anonymized data, this study is exempt from ethical review (CNS Resolution no. 510/2016).

## RESULTS

The analytical sample includes 117,116 students in 2019 and 99,471 in 2024 (Table 1). The proportion with >3 hours/day of television increased by 84.5%, whereas the proportion with sitting time >3 hours/day decreased by 7.0%. Insufficiently active students predominated in both years, despite the relative increase of 10.5% in sufficient physical activity.

**Table 1.**
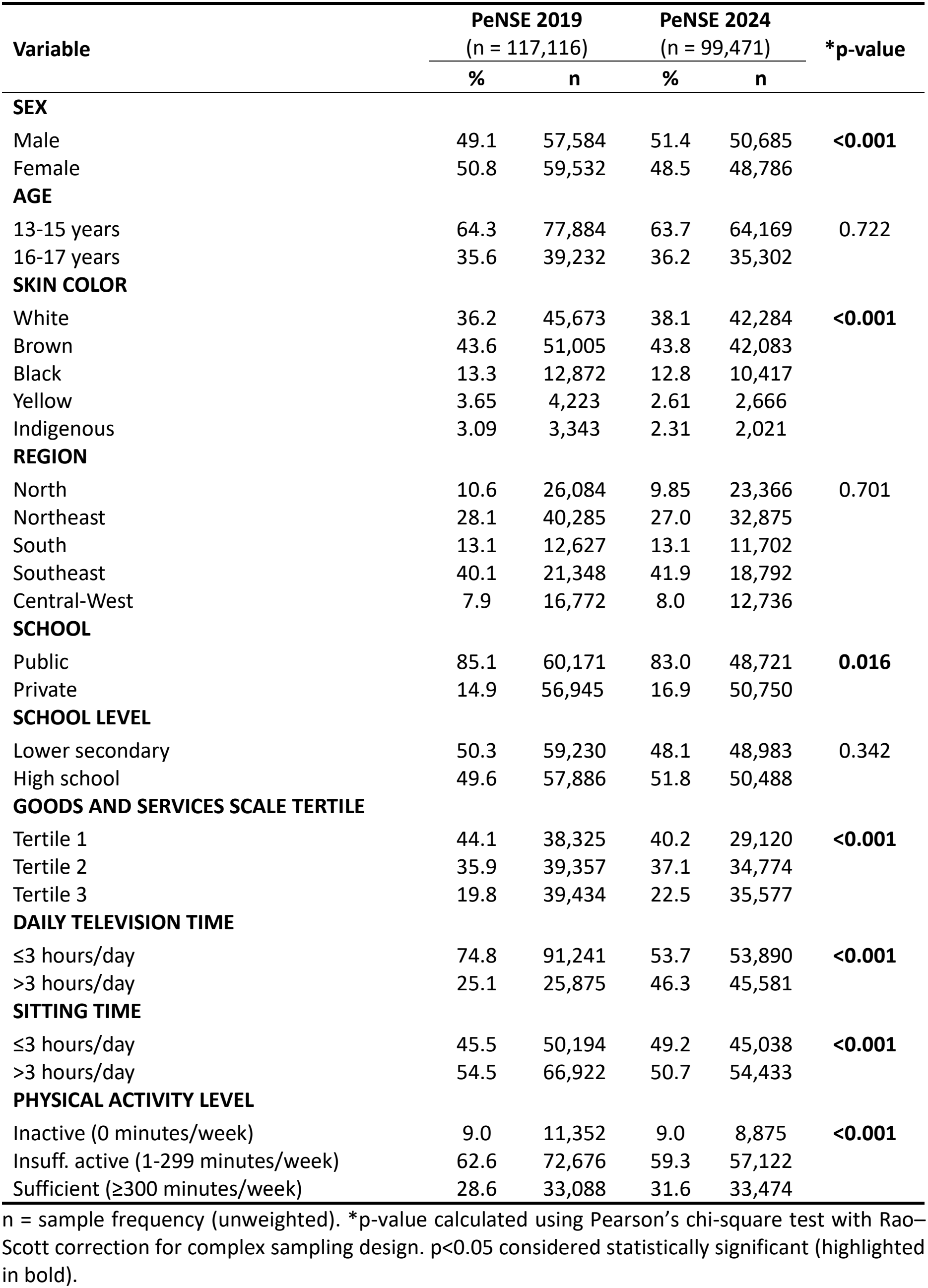
Distribution of sociodemographic and school-related characteristics and physical activity levels of adolescents according to survey year, National Survey of School Health (PeNSE) 2019 and 2024.

| **Variable** | **PeNSE 2019**<br>(n = 117,116) |  | **PeNSE 2024**<br>(n = 99,471) |  | **\*p-value** |
|  | **%** | **n** | **%** | **n** |  |
|---|---|---|---|---|---|
| **SEX** |  |  |  |  |  |
| Male | 49.1 | 57,584 | 51.4 | 50,685 | **<0.001** |
| Female | 50.8 | 59,532 | 48.5 | 48,786 |  |
| **AGE** |  |  |  |  |  |
| 13-15 years | 64.3 | 77,884 | 63.7 | 64,169 | 0.722 |
| 16-17 years | 35.6 | 39,232 | 36.2 | 35,302 |  |
| **SKIN COLOR** |  |  |  |  |  |
| White | 36.2 | 45,673 | 38.1 | 42,284 | **<0.001** |
| Brown | 43.6 | 51,005 | 43.8 | 42,083 |  |
| Black | 13.3 | 12,872 | 12.8 | 10,417 |  |
| Yellow | 3.65 | 4,223 | 2.61 | 2,666 |  |
| Indigenous | 3.09 | 3,343 | 2.31 | 2,021 |  |
| **REGION** |  |  |  |  |  |
| North | 10.6 | 26,084 | 9.85 | 23,366 | 0.701 |
| Northeast | 28.1 | 40,285 | 27.0 | 32,875 |  |
| South | 13.1 | 12,627 | 13.1 | 11,702 |  |
| Southeast | 40.1 | 21,348 | 41.9 | 18,792 |  |
| Central-West | 7.9 | 16,772 | 8.0 | 12,736 |  |
| **SCHOOL** |  |  |  |  |  |
| Public | 85.1 | 60,171 | 83.0 | 48,721 | **0.016** |
| Private | 14.9 | 56,945 | 16.9 | 50,750 |  |
| **SCHOOL LEVEL** |  |  |  |  |  |
| Lower secondary | 50.3 | 59,230 | 48.1 | 48,983 | 0.342 |
| High school | 49.6 | 57,886 | 51.8 | 50,488 |  |
| **GOODS AND SERVICES SCALE TERTILE** |  |  |  |  |  |
| Tertile 1 | 44.1 | 38,325 | 40.2 | 29,120 | **<0.001** |
| Tertile 2 | 35.9 | 39,357 | 37.1 | 34,774 |  |
| Tertile 3 | 19.8 | 39,434 | 22.5 | 35,577 |  |
| **DAILY TELEVISION TIME** |  |  |  |  |  |
| ≤3 hours/day | 74.8 | 91,241 | 53.7 | 53,890 | **<0.001** |
| >3 hours/day | 25.1 | 25,875 | 46.3 | 45,581 |  |
| **SITTING TIME** |  |  |  |  |  |
| ≤3 hours/day | 45.5 | 50,194 | 49.2 | 45,038 | **<0.001** |
| >3 hours/day | 54.5 | 66,922 | 50.7 | 54,433 |  |
| **PHYSICAL ACTIVITY LEVEL** |  |  |  |  |  |
| Inactive (0 minutes/week) | 9.0 | 11,352 | 9.0 | 8,875 | **<0.001** |
| Insuff. active (1-299 minutes/week) | 62.6 | 72,676 | 59.3 | 57,122 |  |
| Sufficient (≥300 minutes/week) | 28.6 | 33,088 | 31.6 | 33,474 |  |

n = sample frequency (unweighted). \*p-value calculated using Pearson’s chi-square test with Rao–Scott correction for complex sampling design. p<0.05 considered statistically significant (highlighted in bold).

The prevalence of sufficient physical activity (≥300 minutes/week) was higher among males in both years, but the relative increase was more pronounced among females (20.3% vs 3.6%) (Table 2). Increases were also notable among students from private schools (36.6% vs. 5.3% in public schools) and from the second (10.6%) and third socioeconomic tertiles (19.8%), with no significant variation in the first. Regarding age groups, relative increases of 10.3% among students aged 13 to 15 years and of 11.6% among those aged 16 to 17 years were also observed. As for skin color, relative increases of 15.6% among White students and of 8.6% among Brown students were observed. There was no significant change among Black, Yellow or Indigenous students. Regionally, increases were observed in the Northeast (13.1%), Southeast (10.0%) and Central-West (17.2%), whereas the North and South showed no significant variations. Regarding school level, increases of 6.4% were observed among lower secondary students and of 15.0% among high school students.

**Table 2.** Prevalence of sufficient total physical activity (≥300 minutes/week) among Brazilian school students according to sociodemographic and school-related characteristics and socioeconomic level, National Survey of School Health (PeNSE) 2019 and 2024.

| **Variable** | **PeNSE 2019** |  | **PeNSE 2024** |  | **\*p-value** |
|  | **% (95%CI)** | **n** | **% (95%CI)** | **n** |  |
|---|---|---|---|---|---|
| **SUFFICIENT** | 28.6 (27.8-29.4) | 33,088 | 31.6 (30.7-32.5) | 33,474 | **<0.001** |
| **SEX** |  |  |  |  |  |
| Male | 39.3 (38.3-40.4) | 57,584 | 40.7 (39.6-41.9) | 50,685 | **0.048** |
| Female | 18.2 (17.3-19.0) | 59,532 | 21.9 (20.9-22.8) | 48,786 | **<0.001** |
| **AGE** |  |  |  |  |  |
| 13-15 years | 29.1 (28.3-30.0) | 77,884 | 32.1 (31.1-33.1) | 64,169 | **<0.001** |
| 16-17 years | 27.5 (26.1-28.9) | 39,232 | 30.7 (29.4-32.0) | 35,302 | **<0.001** |
| **SKIN COLOR** |  |  |  |  |  |
| White | 28.2 (27.0-29.5) | 45,673 | 32.6 (31.3-33.9) | 42,284 | **<0.001** |
| Brown | 28.0 (27.1-29.0) | 51,005 | 30.4 (29.4-31.5) | 42,083 | **<0.001** |
| Black | 31.3 (29.7-32.9) | 12,872 | 32.8 (30.9-34.7) | 10,417 | 0.219 |
| Yellow | 26.2 (23.3-29.1) | 4,223 | 30.7 (26.8-34.6) | 2,666 | 0.069 |
| Indigenous | 30.7 (27.0-34.4) | 3,343 | 30.9 (27.2-34.7) | 2,021 | 0.929 |
| **REGION** |  |  |  |  |  |
| North | 27.6 (25.7-29.5) | 26,084 | 29.0 (27.3-30.6) | 23,366 | 0.192 |
| Northeast | 24.5 (23.5-25.6) | 40,285 | 27.7 (26.6-28.8) | 32,875 | **<0.001** |
| South | 33.3 (31.2-35.4) | 12,627 | 35.4 (33.2-37.5) | 11,702 | 0.183 |
| Southeast | 29.9 (28.4-31.5) | 21,348 | 32.9 (30.9-34.9) | 18,792 | **0.006** |
| Central-West | 29.6 (28.1-31.0) | 16,772 | 34.7 (33.0-36.4) | 12,736 | **<0.001** |
| **SCHOOL** |  |  |  |  |  |
| Public | 28.5 (27.6-29.4) | 60,171 | 30.0 (29.0-31.1) | 48,721 | **0.022** |
| Private | 28.7 (27.7-29.7) | 56,945 | 39.2 (38.0-40.4) | 50,750 | **<0.001** |
| **SCHOOL LEVEL** |  |  |  |  |  |
| Lower secondary | 29.9 (28.9-30.8) | 59,230 | 31.8 (30.7-32.9) | 48,983 | **0.009** |
| High school | 27.3 (26.0-28.5) | 57,886 | 31.4 (30.1-32.7) | 50,488 | **<0.001** |
| **GOODS AND SERVICES SCALE TERTILE** |  |  |  |  |  |
| Tertile 1 | 27.7 (26.2-29.0) | 38,325 | 28.1 (27.0-29.2) | 29,120 | 0.266 |
| Tertile 2 | 28.4 (27.3-29.5) | 39,357 | 31.4 (30.0-32.9) | 34,774 | **<0.001** |
| Tertile 3 | 31.8 (30.5-33.1) | 39,434 | 38.1 (36.3-39.8) | 35,577 | **<0.001** |

95%CI = 95% confidence interval; n = sample frequency (unweighted). \*p-value calculated using Pearson’s chi-square test with Rao–Scott correction for complex sampling design. p<0.05 considered statistically significant (highlighted in bold).

### PeNSE 2019 PeNSE 2024

Table 3 presents the mean and percentiles of total physical activity time according to sex and survey year. An increase of 10.08 minutes per week in mean total physical activity time was observed between 2019 and 2024. Considering the assessment by sex, girls showed an increase of 14.91 minutes per week in the mean between the two periods, whereas no significant differences were observed among boys.

**Table 3.** Mean and percentiles of total physical activity time according to sex and survey year, National Survey of School Health (PeNSE) 2019 and 2024.

| **Statistic** | **Population Stratum (95%CI; SD)** |  | **<sup>\*</sup>p-value (β)** |
|  | **TOTAL PeNSE 2019** | **TOTAL PeNSE 2024** |  |
|---|---|---|---|
| Mean (95%CI; SD) | 224.0 (219.9-228.1; ±205.7) | 234.1 (229.4-238.7; ±208.3) | **<0.001** (+10.08) |
| P10 | 5 | 5 |  |
| P25 | 60 | 65 |  |
| P50 | 165 | 180 |  |
| P75 | 330 | 355 |  |
| P90 | 530 | 550 |  |
|  | **MALE PeNSE 2019** | **MALE PeNSE 2024** |  |
| Mean (95%CI; SD) | 283.1 (278.1-288.0; ±223.5) | 283.4 (278.4-288.3; ±222.9) | 0.936 (+0.29) |
| P10 | 35 | 30 |  |
| P25 | 105 | 105 |  |
| P50 | 230 | 235 |  |
| P75 | 420 | 425 |  |
| P90 | 610 | 610 |  |
|  | **FEMALE PeNSE 2019** | **FEMALE PeNSE 2024** |  |
| Mean (95%CI; SD) | 167.0 (162.5-171.5; ±168.4) | 181.9 (177.7-186.1; ±177.3) | **<0.001** (+14.91) |
| P10 | 0 | 0 |  |
| P25 | 45 | 45 |  |
| P50 | 120 | 135 |  |
| P75 | 245 | 275 |  |
| P90 | 400 | 430 |  |

95%CI = 95% confidence interval; SD = standard deviation; P = percentile. <sup>\*</sup>Differences between means tested by linear regression adjusted for the complex sampling design, with robust Wald test. p<0.05 considered statistically significant (highlighted in bold).

In the adjusted model (Table 4), the prevalence of sufficient physical activity was 48% lower among girls and 7% lower among those with sitting time >3 hours/day. Compared with the North, it was 9% lower in the Northeast and 8%, 20% and 10% higher in the South, Southeast and Central-West, respectively. It was also 4% higher among Brown students and 9% higher among Black students (vs. White), 11% higher in private schools (vs. public), 4% and 17% higher in the second and third tertiles (vs. first) and 5% higher in 2024 (vs. 2019).

**Table 4.** Factors associated with sufficient total physical activity time (≥300 minutes/week) among Brazilian school students, National Survey of School Health (PeNSE) 2019 and 2024.

| **Factor** | **Crude Model** |  | **Adjusted Model** |  |
|  | **PR (95%CI)** | **p-value** | **PR (95%CI)** | **p-value** |
|---|---|---|---|---|
| **SEX** |  |  |  |  |
| Male | 1 | **-** | 1 | **-** |
| Female | 0.51 (0.50–0.53) | **<0.001** | 0.52 (0.50–0.54) | **<0.001** |
| **AGE** |  |  |  |  |
| 13-15 years | 1 | **-** | 1 | **-** |
| 16-17 years | 0.96 (0.93–0.99) | **0.022** | 0.98 (0.94–1.02) | 0.362 |
| **SKIN COLOR** |  |  |  |  |
| White | 1 | - | 1 | **-** |
| Brown | 0.96 (0.93–0.99) | **0.007** | **1.04 (1.00–1.07)** | **0.028** |
| Black | 1.05 (1.01–1.10) | **0.022** | **1.09 (1.04–1.15)** | **<0.001** |
| Yellow | 0.96 (0.88–1.04) | 0.309 | **0.99 (0.91–1.07)** | 0.728 |
| Indigenous | 1.04 (0.95–1.13) | 0.400 | **1.07 (0.99–1.16)** | 0.106 |
| **REGION** |  |  |  |  |
| North | 1 | - | 1 | **-** |
| Northeast | 0.92 (0.87–0.97) | **0.002** | 0.91 (0.86–0.96) | **<0.001** |
| South | 1.11 (1.05–1.18) | **<0.001** | 1.08 (1.02–1.15) | **0.011** |
| Southeast | 1.21 (1.14–1.28) | **<0.001** | 1.20 (1.13–1.28) | **<0.001** |
| Central-West | 1.13 (1.07–1.20) | **<0.001** | 1.10 (1.04–1.16) | **0.002** |
| **SCHOOL** |  |  |  |  |
| Public | 1 | - | 1 | **-** |
| Private | 1.16 (1.12–1.20) | **<0.001** | 1.11 (1.07–1.15) | **<0.001** |
| **SCHOOL LEVEL** |  |  |  |  |
| Lower secondary | 1 | - | 1 | **-** |
| High school | 0.95 (0.92–0.98) | **0.001** | 0.99 (0.95–1.03) | 0.649 |
| **GOODS AND SERVICES SCALE TERTILE** |  |  |  |  |
| Tertile 1 | 1 | **-** | 1 | **-** |
| Tertile 2 | 1.08 (1.05–1.12) | **<0.001** | 1.04 (1.01–1.07) | **0.018** |
| Tertile 3 | 1.27 (1.23–1.31) | **<0.001** | 1.17 (1.13–1.22) | **<0.001** |
| **DAILY TELEVISION TIME** |  |  |  |  |
| ≤3 hours/day | 1 | **-** | 1 | **-** |
| >3 hours/day | 0.97 (0.94–1.00) | **0.039** | 0.99 (0.96–1.02) | 0.620 |
| **SITTING TIME** |  |  |  |  |
| ≤3 hours/day | 1 | **-** | 1 | **-** |
| >3 hours/day | 0.93 (0.91–0.96) | **<0.001** | 0.93 (0.90–0.96) | **<0.001** |
| **SURVEY YEAR** |  |  |  |  |
| 2019 | 1 | **-** | 1 | **-** |
| 2024 | 1.04 (1.01–1.08) | **0.015** | 1.05 (1.01–1.08) | **0.008** |

PR = prevalence ratio; 95%CI = 95% confidence interval. Prevalence ratios estimated by Poisson regression with robust variance, considering the complex sampling design. The adjusted model included region, sex, age group, skin color, school administrative status, education stage, sitting time, television time, goods and services scale and survey year. p<0.05 considered statistically significant (highlighted in bold).

## DISCUSSION

This study evaluated the temporal variation in indicators of sedentary behavior and physical activity time among Brazilian school students aged 13 to 17 years, contrasting the scenario before the COVID-19 pandemic (PeNSE 2019) with the period of consolidation of the return to in-person activities (PeNSE 2024). The findings reveal the coexistence of distinct trends: on the one hand, an increase in television exposure was observed; on the other, there was a subtle reduction in sitting time >3 hours/day, in addition to a statistically significant increase in the proportion of adolescents who met the recommendation for sufficient physical activity (≥300 minutes/week) and in the mean minutes of physical activity per week.

Considering sedentary behavior, there was a notable relative increase of 84.5% in the proportion of students exceeding three hours of television per day, the limit recommended by the SBP for screen exposure, although the present indicator considers exclusively one type of device^22^. This change may reflect the implications of the COVID-19 pandemic for youth habits, since, according to other authors, mobility restrictions and longer periods spent at home favored the expansion of time devoted to screens, whether for recreation or for maintaining social interaction^14^. The persistence of high levels of television exposure after the resumption of usual activities in the post-pandemic period may indicate that this behavior pattern did not follow this recovery process, allowing the incorporation of habits harmful to adolescent health. Regarding sitting time, sitting for >3 hours/day was associated with a lower prevalence of sufficient physical activity (PR = 0.93; 95%CI: 0.90-0.96; p<0.001), a finding consistent with a meta-analysis that identified a negative, although small, association between sedentary behavior and physical activity in children and adolescents^23^.

The positive variation in the proportion of students with sufficient physical activity (≥300 minutes/week) contrasts with the reduction described during the COVID-19 pandemic, reported by other studies^12,13^, and may indicate the recovery of physical activity levels after the return to in-person activities, although the literature shows that this recovery was not uniform^15,16,17^. It is noteworthy that it occurred even with greater television exposure, which suggests that the two behaviors may coexist. However, we highlight that approximately two thirds of students still remain below the cut-off point of minutes per week adopted by IBGE^20,21^. Furthermore, the increase in the overall mean in our study was mainly marked by the change in the behavior of females. This gain was not distributed homogeneously: among girls, the lower percentiles remained unchanged, whereas the median and upper percentiles increased. This suggests that the increase observed in the mean was more influenced by students who already had high levels of physical activity. Despite this, the adjusted model demonstrated the persistence of the described historical trend of lower physical activity among female adolescents (PR=0.52; 95%CI: 0.50–0.54; p<0.001)^24^. Although the difference between the sexes in mean weekly physical activity time has decreased, the results show that female sex still remains a factor associated with lower physical activity.

In addition, school administrative status appears to influence physical activity. While the prevalence of sufficient physical activity (≥300 minutes/week) increased from 28.7% to 39.2% among private school students, who represent the minority of Brazilian students, the increase in the public system was modest (28.5% to 30.0%). Moreover, even in the adjusted model, attending a private school was a factor independently associated with a higher prevalence of sufficient physical activity (PR = 1.11; 95%CI: 1.07–1.15; p<0.001). Another Brazilian cross-sectional study identified better infrastructure conditions and availability of materials for physical activity in private educational institutions^25^. This difference may help explain the observed scenario. In this sense, it is important to understand the dynamics of inequalities between school administrative types, so that strategies to expand opportunities for physical activity in the public system can be supported.

With regard to socioeconomic determinants, the prevalence of sufficient physical activity (≥300 minutes/week) increased in the upper tertiles of the goods and services scale, which already showed a higher prevalence than the first tertile. A similar result was observed among adolescents in São Paulo^26^. This gradient may reflect unequal access to clubs, gyms, recreational spaces, sports equipment and extracurricular activities. The advantage, however, may not extend to all domains of physical activity. A previous study using PeNSE data showed that leisure-time activity increases with maternal education, whereas active commuting to school is higher among students whose mothers have less education^27^. Even so, when the prevalence of sufficient physical activity is considered, students in the first tertile remain at a disadvantage, which places them as a priority group for promotion actions.

In addition to individual and family conditions, environmental and sociocultural factors may influence physical activity. In low- and middle-income countries, the presence of recreational facilities was associated with greater leisure-time physical activity, and safety from crime at night with greater total physical activity^28^. In Brazil, adolescents from João Pessoa who perceived their neighborhood as diversified and safe devoted more time to recreational activities^29^. Sociocultural aspects also deserve attention: in Pelotas, physical activity in early adolescence was associated with socializing with friends and, according to the authors, is often seen as competing with family values^30^. Since Brazilian regions differ in infrastructure, safety and cultural habits, we hypothesize that the unequal distribution of these factors may help explain the regional differences observed in this study.

This study has limitations. The cross-sectional design does not allow causal relationships to be established, and the comparison between the 2019 and 2024 editions of PeNSE, although it allows variations in the indicators between the two periods to be identified, does not make it possible to characterize trajectories across the entire historical series. Thus, it is not possible to determine whether the observed differences represent changes associated with the pandemic period or the continuation of trends that already existed before the COVID-19 pandemic. Regarding measurement, the information is self-reported and subject to recall and social desirability biases. In addition, the aggregate physical activity indicator does not allow the identification of possible differences in temporal trends among the domains that make up this indicator. Finally, because this is a survey conducted in the school environment, the results are not necessarily generalizable to all Brazilian adolescents, especially those who do not attend school.

## CONCLUSION

Between 2019 and 2024, a slight increase was observed in the prevalence of sufficiently active Brazilian students aged 13 to 17 years, driven mainly by girls. Even so, about two thirds did not reach 300 minutes per week of accumulated physical activity. In the same period, the proportion of students with >3 hours/day of television increased, while sitting time showed a slight reduction. Inequalities by sex, region, school administrative status and socioeconomic level reinforce the need for strategies that expand opportunities for physical activity and reduce sedentary behavior, with priority for disadvantaged groups.

## Data Availability

All data used are available online at https://www.ibge.gov.br/estatisticas/sociais/populacao/9134-pesquisa-nacional-de-saude-do-escolar.html?=&t=microdados

## Notes

The authors declare no conflict of interest in conducting this study.

### Competing Interest Statement

The authors have declared no competing interest.

### Author Declarations

This study ONLY use available human data available from the National Survey of School Health (PeNSE), provided by Brazilian Institute of Geography and Statistics (IBGE) - Brazilian Ministry of Health. Data can be download at: https://www.ibge.gov.br/estatisticas/sociais/populacao/9134-pesquisa-nacional-de-saude-do-escolar.html?=&t=microdados The National Research Ethics Committee approved the PeNSE 2019 (opinion no. 3.249.268 of 04/08/2019) and PeNSE 2024 (opinion 6.741.092 of 03/04/2024) editions. Informed consent was provided by the participants, and the research was approved by the participating institutions and education departments. Because it uses public and anonymized data, this study is exempt from ethical review (CNS Resolution no. 510/2016).

